# Income-Based Inequalities in HIV and Sexually Transmitted and Bloodborne Infections in Manitoba, Canada: A Population-Based Study, 2012–2021

**DOI:** 10.64898/2026.12.20.26371054

**Authors:** Souradet Y. Shaw, Nathan C. Nickel, Kevin John Friesen, Laverne Gervais, Tracie Afifi, Lisa M. Lix, Krisi Lambos, Marissa L. Becker, Robert R. Lorway, Lisa Lazarus, Leigh M. McClarty, Jason Kindrachuk, Lyle R. McKinnon, Derek R. Stein

## Abstract

**Background:** HIV and other sexually transmitted and bloodborne infections (STBBI) disproportionately affect socioeconomically disadvantaged populations. However, contemporary population-based evidence characterizing socioeconomic inequalities across multiple STBBI remains limited. We examined trends in HIV, infectious syphilis, chlamydia (CT), and gonorrhea (GC) in Manitoba, Canada, from 2012–2021, focusing on area-level income inequalities.

**Methods:** We conducted retrospective, population-based analyses using linked administrative healthcare and laboratory data from the Manitoba Centre for Health Policy. Diagnosis rates per 100,000 person-years (PY) and 95% confidence intervals (CI) were calculated for residents aged ≥16 years, stratified by area-level income quintile (IQ). Absolute rate differences (ARD), rate ratios (RR), and attributable fractions among the exposed compared rates between the lowest (IQ1) and highest (IQ5) income quintiles. Income-related inequalities were visualized using equiplots across three time periods.

**Results:** Although HIV diagnosis rates remained relatively stable, syphilis rates increased more than tenfold over the study period. Substantial income-related inequalities persisted across all four infections. Pooled ARDs (IQ1 versus IQ5) were largest for CT (1,015.6; 95% CI: 999.9–1,032.2), followed by GC (494.1; 484.0–504.3), syphilis (156.4; 150.1–162.3), and HIV (15.5; 13.6–17.4). Conversely, relative inequalities were largest for GC (RR: 11.8), followed by syphilis (8.0), HIV (7.3), and CT (4.8). Residents of IQ1 communities accounted for more than half of all GC and HIV diagnoses.

**Conclusions:** Substantial socioeconomic inequalities persisted across STBBI despite markedly different epidemiological trajectories. Incorporating absolute and relative measures of socioeconomic inequality into routine surveillance could inform the equitable allocation of public health resources and the evaluation of STBBI prevention, testing, and care strategies.

## INTRODUCTION

Sexually transmitted and bloodborne infections (STBBI), including HIV, chlamydia (CT), gonorrhea (GC), and syphilis, remain among the most pervasive reportable communicable diseases. These infections cause significant morbidity, contribute to adverse reproductive and perinatal outcomes, and disproportionately affect socially marginalized populations.^1–3^ It has been estimated that >1 million curable STBBI occur daily globally, with substantial long-term health sequelae including pelvic inflammatory disease, infertility, and enhanced HIV transmission.^1, 4^ The resurgence of STBBI in high-income countries over the last two decades has been well documented. In the United States, CT, GC, and syphilis have each reached multi-decade highs.^5, 6^ Parallel trends have been observed in Canada: national surveillance data indicate that CT and GC cases increased several fold between 2000 and 2021, while infectious syphilis, once rare, has exhibited a more than tenfold increase in incidence.^7–9^ HIV incidence, though relatively stable nationally, demonstrates persistent heterogeneity by region and population group.^8, 10^ Manitoba, a central Canadian province, has reported some of the highest STBBI rates among the Canadian provinces, with rates of HIV and infectious and congenital syphilis substantially exceeding national rates.^7, 8, 11^

These shifting epidemiologic patterns underscore the complex interplay of behavioral, social, and structural determinants of risk. While individual behaviors influence transmission likelihood, enduring inequalities in social determinants, such as poverty, housing instability, unequal access to healthcare, and systemic discrimination sharply shape exposure, disease progression, and outcomes.^12–15^ Understanding STBBI disparities requires integration of socioeconomic context into surveillance; the persistence of socioeconomic inequalities across diseases with different etiologies and epidemiological trajectories is consistent with the theory of fundamental social causes of health inequalities.^16^ This theory posits that socioeconomic resources shape individuals’ capacity to avoid health risks and benefit from advances in prevention and treatment, even as the mechanisms through which inequalities are produced change over time. Examining multiple STBBI concurrently provides an opportunity to characterize the extent to which socioeconomic inequalities are shared across infections with distinct transmission dynamics and prevention and treatment options.

Socioeconomic status (SES) is a robust determinant of various health outcomes. Classic frameworks by Adler and Newman link low income, limited education, and constrained social resources to increased vulnerability for infectious conditions.^17^ Multiple studies have demonstrated associations between neighbourhood poverty and STBBI incidence.^18–22^ For example, Holtgrave and Crosby documented neighbourhood poverty as one of the strongest predictors of syphilis and HIV case concentrations in urban American settings. Canadian evidence on socioeconomic disparities in STBBI is emerging;^23–26^ a study of Indigenous and Caucasian people living with HIV in Ontario found that Indigenous participants had 2.2 times the odds of income insecurity than their comparison group.^23^ CT, GC and a co-infection between the two STBBIs were clustered narrowly in some of the most socio-economically deprived areas in Winnipeg.^25, 26^ A nationally-representative survey found that respondents living in the most materially-deprived areas in Canada were 40% less likely to be tested for HIV or know about their testing options.^27^ A study in Ontario showed that people experiencing homelessness had a disproportionately high burden of syphilis at 9.2% seropositivity,^28^ echoing a Manitoba study which found syphilis prevalence was 38% among unhoused individuals living with HIV.^29^ However, few studies in Canada have examined income gradients across multiple STBBI simultaneously, and despite some of the highest STBBI rates in Canada, the literature describing trends in income inequalities and STBBI across Manitoba’s population is even more sparse.

Population-level incidence may obscure socioeconomic differences in disease burden, particularly as STBBI epidemiology changes. Using linked, population-based administrative healthcare and laboratory data, we characterized trends in HIV, infectious syphilis, CT, and GC diagnoses in Manitoba between 2012 and 2021, quantifying absolute and relative inequalities across area-level income quintiles to inform equitable prevention, testing, and care.

## METHODS

### Study Design and Data Sources

We conducted a retrospective, population-based analysis using linked de-identified administrative and laboratory data held within the Manitoba Centre for Health Policy (MCHP) Population Health Research Data Repository.^30^ The Repository includes: Manitoba Health Insurance Registry, physician billing claims, hospital discharge abstracts, drug dispensation data, and provincial public health laboratory diagnostic records from Cadham Provincial Laboratory (CPL). These data capture nearly all healthcare encounters and STBBI testing for Manitoba residents and can be linked through scrambled personal health identification numbers (PHINs).

### Study Population & Definitions

The study population included all individuals aged ≥16 years registered with Manitoba Health (the single insurer in Manitoba) between January 1, 2012 and December 31, 2021. CPL data were only available in MCHP up to December 31, 2021, and thus the study period ended at that date. Person-years (PY) of follow-up were calculated for each calendar year.

Outcomes for this study were positive test results for HIV, infectious syphilis, CT/GC, identified through CPL records and case definitions aligned with Manitoba public health surveillance protocols. Neighborhood-level average household income measures were derived from Canadian census data (2011, 2016) and linked to individuals via residential postal code at the census dissemination area level. These were used to create income quintiles (IQ): IQ1 (lowest) to IQ5 (highest), combining both rural and urban quintiles.

### Statistical Analysis

To best inform public health policymaking and priority setting, we framed our analyses in a descriptive epidemiology framework,^31, 32^ focusing on differences by income quintile, using absolute and relative epidemiologic measures to quantify inequalities.^33, 34^ We calculated annual incidence rates (cases per 100,000 PY) with exact 95% confidence intervals (95% CI) for each STBBI, stratified by income quintile and three time periods: 2012-2015, 2016-2019, and 2020-2021, reflecting important shifts in the epidemiology of STBBI in Manitoba, as well as the arrival of the COVID-19 pandemic. Income gradients across IQs were visualized using equiplots for each STBBI and time period. Absolute rate differences (ARDs), crude rate ratios (RRs), and attributable fraction among the exposed (AFE) were calculated, comparing rates in the lowest income quintile (IQ1) to those in the highest income quintile (IQ5) for the entire study period. For AFEs, living in the lowest income quintile communities were considered as the “exposure”.^26^ Absolute comparisons enable policymakers to better understand the public health impact of gradients in STBBI incidence, by income quintile.^31^ The AFE quantified the proportion of the observed diagnosis rate in IQ1 communities that exceeded the corresponding rate in IQ5 communities. Given the area-level measurement of income and the descriptive nature of the analyses, these estimates were not interpreted as causal or directly preventable fractions. SAS 9.3 and Stata 19.0 were used for analyses. This project received ethics approval from the Human Research Ethics Board at the University of Manitoba (HS27010).

## RESULTS

Table 1 shows the frequency and crude rates and 95% CI of each STBBI, by income quintile and time periods. CT was the most reported STBBI across the entire study period, with 64,447 positive test results recorded, followed by GC, at 21,722. CT increased from 580.5 per 100,000 PY (95% CI: 573.2-587.9) in 2012-2015 to 650.7 per 100,000 PY (95% CI: 643.1-658.3) in 2016-2019; CT rates decreased to 523.2 per 100,000 PY (95% CI: 513.8-532.8) in 2020-2021. GC saw a doubling of rates between 2012-2015 and 2016-2019 (106.2 vs. 276.4 per 100,000 PY), while HIV rates were similar across the three time periods. There was a dramatic increase for syphilis from 16.5 per 100,000 PY (95% CI: 15.1-18.0) in 2012-2015, to 87.5 per 100,000 PY (95% CI: 84.8-90.3) in 2016-2019, to 171.2 per 100,000 PY (95% CI: 165.8-176.7) in 2020-2021. For all pathogens and across all time periods, a pronounced income-related gradient was observed by IQs, with rates in the lowest IQ (IQ1) substantially higher than those in the highest IQ (IQ5). For example, in 2020-2021, the syphilis rate in IQ1 communities was 340.7 per 100,000 PY (95% CI: 324.3-357.8), compared to 42.1 per 100,000 PY (95% CI: 36.5-48.6) in IQ5 communities; this amounted to an over eightfold relative difference in rates. Figure 1 shows the proportion of each pathogen attributable to IQs 1 and 2 (the two lowest area-level income quintiles). For example, 43% of all syphilis cases reported from 2012-2021 were from residents of IQ1; cumulatively, cases from IQs 1 and 2 accounted for almost 75% of all syphilis cases. The persistence of inequalities by IQs are illustrated by equiplots in Figure 2 for each STBBI, stratified by the three time periods.

**Fig. 1.**
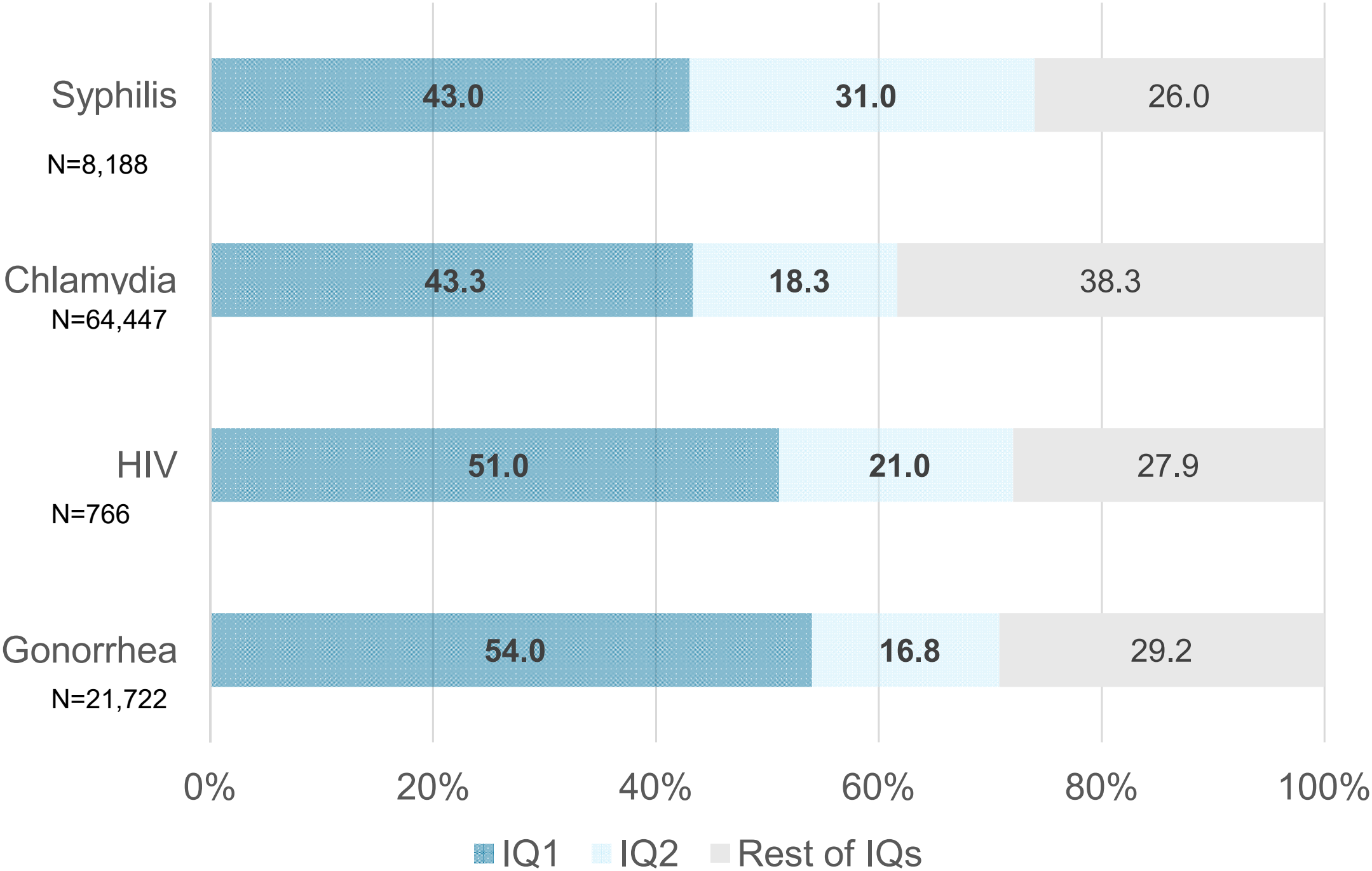
Proportion of HIV, Syphilis, Chlamydia (CT) and Gonorrhea (GC) Cases by Area-Level Income Quintiles (Q1 and Q2 vs. Rest), 2012-2021.

**Fig. 2.**
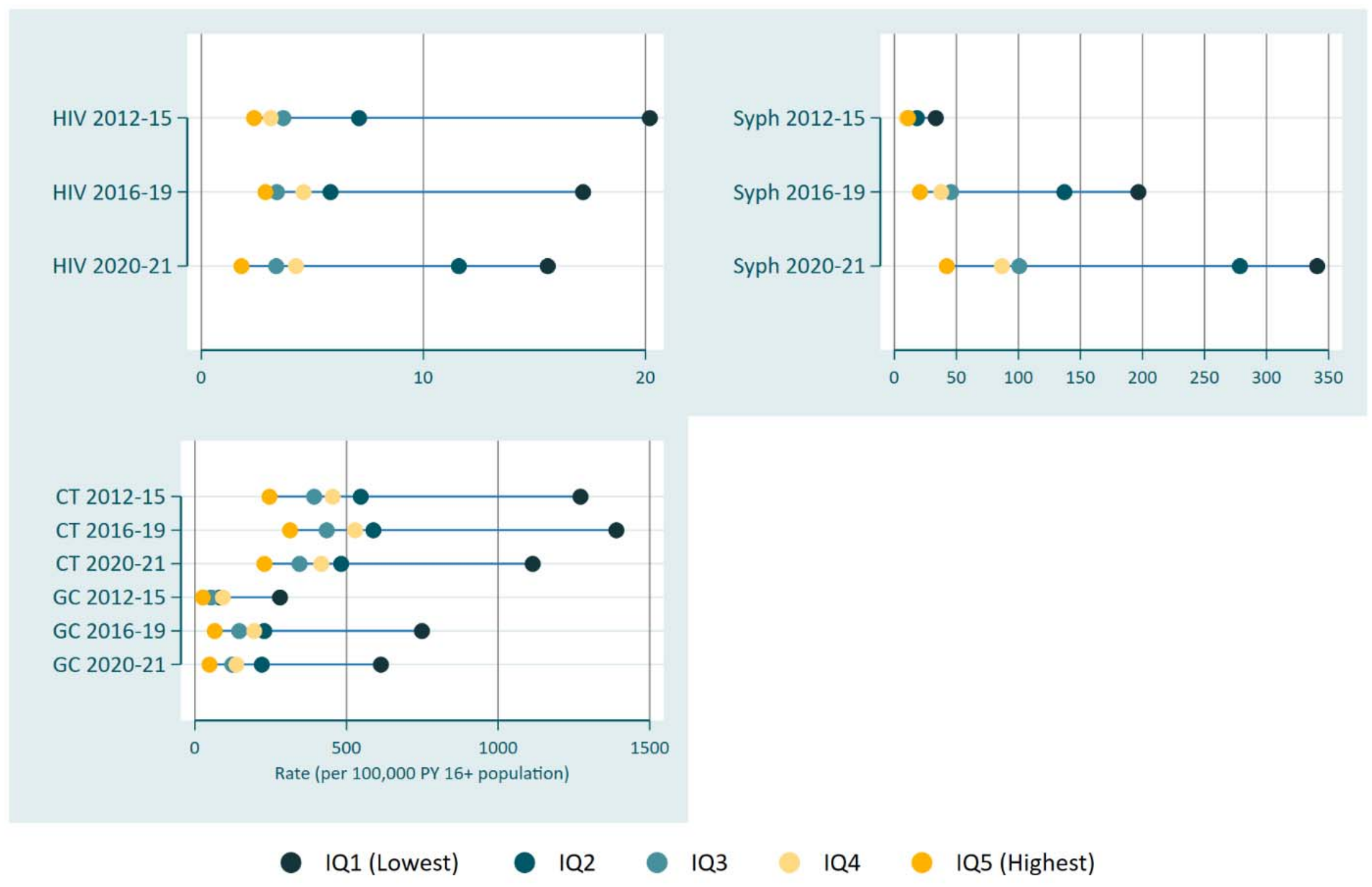
Equiplot of HIV, Syphilis, Chlamydia (CT) and Gonorrhea (GC) rates (per 100,000 Person-Years, 16+ Years of Age) by Area-Level Income Quintile (IQ) and Time Period (2012-2015, 2016-2019, and 2020-2021)

**Table 1.** Frequency, and Crude Rates and 95% Confidence Intervals (95% CI) of HIV, Syphilis, Chlamydia, and Gonorrhea (per 100,000 Person-Years, 16+ Years of Age) by Income Quintile (IQ) and Time Period in Manitoba (2012-2015, 2016-2019, and 2020-2021)*

|  | **Income Quintile** | **2012-2015** |  |  | **2016-2019** |  |  | **2020-2021** |  |  |
|  |  | **No.** | **Rate** | **95% CI** | **No.** | **Rate** | **95% CI** | **No.** | **Rate** | **95% CI** |
|---|---|---|---|---|---|---|---|---|---|---|
| **Infection** |  |  |  |  |  |  |  |  |  |  |
| **Chlamydia** | IQ1 (Low) | 10,577 | 1,271.2 | (1,247.1-1,295.7) | 12,131 | 1,389.8 | (1,365.3-1,414.8) | 5,214 | 1,113.7 | (1,083.9-1,144.3) |
|  | IQ2 | 4,542 | 546.4 | (530.7-562.5) | 5,161 | 588.2 | (572.4-604.5) | 2,120 | 481.9 | (461.8-502.8) |
|  | IQ3 | 3,302 | 392.7 | (379.5-406.3) | 3,833 | 434.2 | (420.7-448.2) | 1,535 | 344.7 | (327.9-362.4) |
|  | IQ4 | 3,774 | 453.6 | (439.3-468.3) | 4,595 | 527.8 | (512.7-543.2) | 1,860 | 416.2 | (397.8-435.6) |
|  | IQ5 (High) | 2,072 | 245.5 | (235.2-256.3) | 2,715 | 313.3 | (301.7-325.3) | 1,016 | 228.7 | (215.0-243.2) |
|  | **Total** | **24,267** | **580.5** | **(573.2-587.9)** | **28,435** | **650.7** | **(643.1-658.3)** | **11,745** | **523.2** | **(513.8-532.8)** |
| **Gonorrhea** | IQ1 (Low) | 2,332 | 280.3 | (269.1-291.9) | 6,531 | 748.2 | (730.3-766.6) | 2,870 | 613.0 | (591.0-635.9) |
|  | IQ2 | 683 | 82.2 | (76.2-88.6) | 2,002 | 228.2 | (218.4-238.4) | 968 | 220.0 | (206.6-234.3) |
|  | IQ3 | 447 | 53.2 | (48.5-58.3) | 1,286 | 145.7 | (137.9-153.9) | 547 | 122.8 | (113.0-133.6) |
|  | IQ4 | 760 | 91.4 | (85.1-98.1) | 1,700 | 195.3 | (186.2-204.8) | 609 | 136.3 | (125.9-147.6) |
|  | IQ5 (High) | 216 | 25.6 | (22.4-29.2) | 560 | 64.6 | (59.5-70.2) | 211 | 47. 5 | (41.5-54.3) |
|  | **Total** | **4,438** | **106.2** | **(103.1-109.3)** | **12,079** | **276.4** | **(271.5-281.4)** | **5,205** | **231.9** | **(225.6-238.3)** |
| **HIV** | IQ1 (Low) | 168 | 20.2 | (17.4-23.5) | 150 | 17.2 | (14.6-20.2) | 73 | 15.6 | (12.4-19.6) |
|  | IQ2 | 59 | 7.1 | (5.5-9.2) | 51 | 5.8 | (4.4-7.6) | 51 | 11.6 | (8.8-15.3) |
|  | IQ3 | 31 | 3.7 | (2.6-5.2) | 30 | 3.4 | (2.4-4.9) | 15 | 3.4 | (2.0-5.6) |
|  | IQ4 | 26 | 3.1 | (2.1-4.6) | 40 | 4.6 | (3.4-6.3) | 19 | 4.3 | (2.7-6.7) |
|  | IQ5 (High) | 20 | 2.4 | (1.5-3.7) | 25 | 2.9 | (1.9-4.3) | 8 | 1.8 | (1.0-3.6) |
|  | **Total** | **304** | **7.3** | **(6.5-8.1)** | **296** | **6.8** | **(6.0-7.6)** | **166** | **7.5** | **(6.4-8.7)** |
| **Syphilis** | IQ1 (Low) | 209 | 33.3 | (29.0-38.1) | 1,716 | 196.6 | (187.5-206.1) | 1,595 | 340. 7 | (324.3-357.8) |
|  | IQ2 | 113 | 18. 1 | (15.0-21.7) | 1,201 | 136.9 | (129.4-144.8) | 1,225 | 278.4 | (263.3-294.5) |
|  | IQ3 | 68 | 10.7 | (8.4-13.6) | 402 | 45.5 | (41.3-50.2) | 448 | 100.6 | (91.7-110.4) |
|  | IQ4 | 61 | 9.7 | (7.5-12.4) | 328 | 37.7 | (33.8-42.0) | 387 | 86.6 | (78.4-95.7) |
|  | IQ5 (High) | 70 | 11.0 | (8.7-13.9) | 178 | 20.5 | (17.7-23.8) | 187 | 42.1 | (36.5-48.6) |
|  | **Total** | **521** | **16.5** | **(15.1-18.0)** | **3,825** | **87.5** | **(84.8-90.3)** | **3,842** | **171.2** | **(165.8-176.7)** |

\*Based on laboratory reports

Table 2 shows IQ-specific rates of each STBBI over the entire study period, as well as ARDs, RRs, and AFEs, comparing rates in IQ1 communities against those in IQ5 communities. For CT, the rate across the study period in IQ1 communities was 1,284.9 per 100,000 PY, compared to 269.3 per 100,000 PY in IQ5 communities, for an ARD of 1,015.6 per 100,000 PY (95% CI: 999.9-1032.2); for every 100,000 PY, IQ1 areas would see approximately 1,015 more cases than IQ5 areas. This translated to a relative rate of 4.8 (95% CI: 4.6-4.9), and an AFE of 79% (95% CI: 78.4-79.6). For gonorrhea, for every 100,000 PY, IQ1 areas would see approximately 494 more GC cases, compared to 1Q5 areas, for an RR of 11.8 (95% CI: 11.0-12.6), and an AFE of 91.5% (95% CI: 90.39-92.1). ARD for HIV was 15.5 (95% CI: 13.6-17.4), RR was 7.3 (95% CI: 5.5-9.9), and AFE 86.3% (95% CI: 81.8-89.9). For syphilis, for every 100,000 PY, approximately 156 more syphilis positive cases would be seen in IQ1 areas, compared to IQ5 areas, for an RR of 8.0 (95% CI: 7.2-8.9).

**Table 2.**
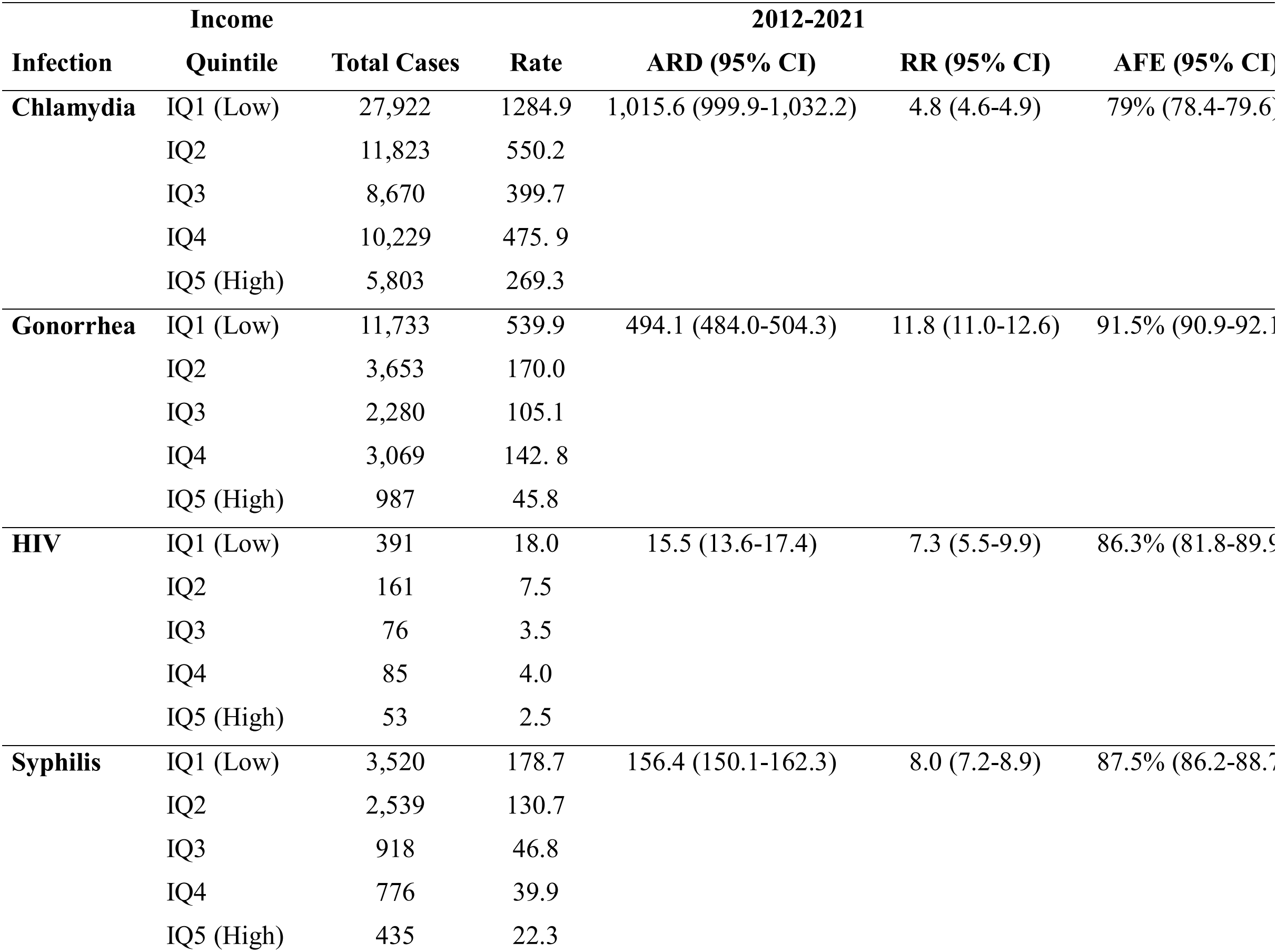
Absolute Rate Difference (ARD), Rate Ratio (RR), and Attributable Fraction Among Exposed (AFE) and 95% Confidence Intervals (95% CI) of HIV, Syphilis, Chlamydia and Gonorrhea, between Lowest and Highest Income Quintiles (IQ) in Manitoba, 2012 to 2021.

## DISCUSSION

This population-based study demonstrated persistent and substantial area-level income inequalities in HIV and other STBBI in Manitoba, Canada, from 2012 to 2021. Across all four infections and study periods, diagnosis rates were consistently highest among residents of communities in the lowest income quintile. Our findings align with previous studies documenting socioeconomic inequalities in STBBI across high-income settings.^18^ By examining multiple STBBI concurrently within the same population over a decade, our study extends this evidence by characterizing both shared and distinct patterns of socioeconomic inequality.

A notable finding was the persistence of socioeconomic inequalities across infections with markedly different epidemiological trajectories. While syphilis and GC rates increased over the study period, CT and HIV rates remained relatively stable. These findings are consistent with the theory of fundamental social causes of health inequalities, whereby socioeconomic inequalities persist even as disease distributions, proximal risk factors, and available prevention and treatment technologies change.^16^ Although the mechanisms underlying these inequalities may differ by infection, their consistency across pathogens suggests the importance of examining shared structural conditions alongside infection-specific determinants of transmission.

Our findings also illustrate the importance of characterizing socioeconomic inequalities using both absolute and relative measures. Although GC exhibited the largest relative inequality, CT accounted for the largest absolute difference in diagnosis rates between the lowest and highest income quintiles. The dramatic increase in syphilis in Manitoba mirrors trends reported elsewhere in Canada and the United States.^7, 35^ However, our analysis further demonstrates how epidemic growth can magnify existing socioeconomic inequalities, with the absolute difference between IQ1 and IQ5 communities increasing more than thirteenfold over the study period. Moreover, absolute and relative inequalities did not necessarily change in parallel: between 2016–2019 and 2020–2021, absolute inequalities in syphilis increased despite a decline in relative inequalities, whereas the converse was observed for GC. These distinctions are consequential for public health priority setting: relative measures characterize the extent of disproportionate burden, whereas absolute measures provide information on the magnitude of excess disease and, thus, associated service needs. Monitoring both is therefore important when evaluating progress toward STBBI control and equity objectives.^33, 34^

The syphilis resurgence disproportionately affected socioeconomically disadvantaged communities. The substantial HIV income gradient echoes studies linking socioeconomic disadvantage to HIV.^36, 37^

The HIV findings are particularly salient considering subsequent developments in Manitoba.^11^ Despite stable overall HIV diagnosis rates during our study period, rates in IQ1 communities exceeded those in IQ5 more than sevenfold. These inequalities preceded the escalation of HIV diagnoses in Manitoba,^38^ and the declaration of a public health emergency in May 2026.^39^ Although our analyses cannot establish how inequalities have evolved since 2021, they illustrate the value of monitoring socioeconomic inequalities during periods of epidemiological stability, when aggregate rates can obscure vulnerabilities. Continued monitoring will be critical to determining whether the emergency response reaches populations in proportion to need.

The magnitude of these inequalities is noteworthy in the context of a publicly funded healthcare system. Although medically necessary services are universally insured in Manitoba, socioeconomic circumstances may shape both exposure to STBBI and the capacity to benefit from prevention, testing, and treatment. Housing instability, food insecurity, and economic precarity may influence sexual partnerships and exposure environments.^17, 40, 41^ At the same time, transportation costs, precarious employment, competing material needs, stigma, and the geographic organization of services may constrain access to healthcare even when direct financial barriers are reduced.^42^ The persistence of socioeconomic inequalities in STBBI therefore underscores the importance of distinguishing universal healthcare coverage from equitable access to and benefit from healthcare services.

In the Canadian context, socioeconomic inequalities must also be understood in relation to the broader historical and structural conditions that shape the distribution of material resources and health. Colonialism, structural racism, discrimination, and ongoing marginalization contribute to disproportionate STBBI burdens among Indigenous Peoples in Canada.^18, 43–45^ Although the present study did not include Indigenous identifiers and therefore could not characterize Indigenous-specific inequalities, important gaps remain in contemporary, community-specific epidemiological evidence on changing STBBI patterns and their underlying social and structural determinants.^43^ Addressing these gaps through Indigenous-led research and surveillance is critical to informing policies and interventions that respond to both increasing infections and their underlying structural drivers.^43^

This study has several strengths. The use of linked, population-based administrative and laboratory data enabled the enumeration of diagnosed infections and corresponding population denominators across Manitoba, reducing reliance on selected clinical or program-based cohorts. The availability of census-linked income measures facilitated a standardized assessment of area-level socioeconomic inequalities over a decade.

Furthermore, examining multiple STBBI concurrently enabled the identification of both shared and distinct patterns of socioeconomic inequality, providing evidence to inform more coordinated public health responses.

Several limitations should be considered when interpreting these findings. First, area-level income may capture both the socioeconomic composition of communities and contextual characteristics relevant to STBBI transmission and access to services. However, it does not necessarily reflect the socioeconomic circumstances of individual residents, and the relative contributions of individual-level and neighbourhood-level factors could not be distinguished. Relatedly, since income quintiles are attached to the Canadian census, specific areas within income quintiles may have changed over our study period; however, it is unlikely drastic shifts in income quintile geographic allocation would have been observed in our study period. Second, the available data did not permit detailed characterization of behavioural and contextual factors, including sexual practices, substance use, and network characteristics. Our descriptive approach was intended to characterize inequalities in diagnosed disease burden rather than elucidate their underlying causal pathways. Third, diagnosis rates reflect both the burden of infection and patterns of testing, which may vary systematically by income group and over time. Consequently, the magnitude of observed inequalities may differ from inequalities in underlying infection incidence. Finally, disruptions to healthcare access, testing, and care-seeking during the early years of COVID-19 pandemic may have resulted in different epidemiological patterns observed in 2020-2021.^46^ Future analyses examining socioeconomic inequalities in testing, test positivity, and engagement with prevention and treatment services would help reveal the mechanisms underlying these findings.

This study demonstrates substantial and widening socioeconomic inequalities in STBBI incidence. Although programs and policies have sought to reduce barriers for people with lower incomes, broader structural conditions continue to shape these inequities.^47^ Rising costs of housing, food, and other necessities disproportionately affect lower-income households and may further constrain access to healthcare, prevention, testing, and treatment.^48^ Addressing income-related disparities in STBBIs will therefore require approaches that extend beyond individual-level interventions to address the social and economic conditions that influence both exposure to infection and access to care.^48^

Advances in biomedical prevention and diagnostic technologies, including point-of-care testing, HIV pre-exposure prophylaxis, and doxycycline post-exposure prophylaxis, have substantially expanded the tools available for STBBI prevention and control. However, their population-level impact depends on the social, cultural, structural, and health-system contexts in which they are introduced.^49, 50^ From a fundamental cause perspective, the introduction of effective technologies may initially widen health inequalities if individuals and communities with greater socioeconomic resources are better positioned to access and benefit from them.^16, 51, 52^ Consequently, implementation strategies must explicitly consider the socioeconomic conditions that shape uptake, rather than assume that expanding the availability of effective technologies will necessarily reduce inequalities in disease burden.^50^

From a programmatic perspective, the consistency of socioeconomic inequalities across STBBI provides a rationale for strengthening integrated approaches to prevention, testing, and care. Although pathogen-specific interventions remain necessary, services addressing HIV, bacterial STBBI, harm reduction, and broader health and social needs may benefit from greater coordination in settings serving socioeconomically disadvantaged populations. Community-based and low-barrier models of service delivery, including outreach, integrated testing, and linkage to social supports, represent potential approaches to addressing shared barriers across infections. Importantly, the success of these approaches should be evaluated not only in terms of overall reductions in disease burden, but also in terms of whether they reduce absolute and relative socioeconomic inequalities.^53^ Extending socioeconomic monitoring beyond diagnoses to testing coverage, prophylaxis uptake, treatment initiation, and engagement in care could identify where inequalities emerge or persist along the STBBI prevention and care continuum. Linking service coverage to disease burden could assess whether programming is commensurate with population needs, including the potentially greater service intensity required in socioeconomically disadvantaged communities.^54^

Despite different epidemiological trajectories, HIV, syphilis, CT, and GC remained disproportionately concentrated in lower-income communities. Beyond reducing overall STBBI incidence, public health must ensure that the benefits of biomedical and diagnostic advances are equitably distributed. Integrating socioeconomic information into routine surveillance, resource allocation, and program evaluation could advance both objectives.

## Data Availability

All data produced in the present study are not available to the public.

## Acknowledgements

“The authors acknowledge the Manitoba Centre for Health Policy for use of data contained in the Manitoba Population Research Data Repository under project #58785 (PHRPC#P2025-64). The results and conclusions are those of the authors and no official endorsement by the Manitoba Centre for Health Policy, Manitoba Health, or other data providers is intended or should be inferred. Data used in this study are from the Manitoba Population Research Data Repository housed at the Manitoba Centre for Health Policy, University of Manitoba and were derived from data provided by Manitoba Health.”

## Author Contributions and Statements and Declarations

### Author Contributions

SYS conceived and designed the study, drafted the initial manuscript, and prepared the figures. KJF conducted the statistical analyses. All authors critically reviewed the manuscript and approved the final version for submission.

### Ethical Considerations

This study was approved by the Human Research Ethics Board at the University of Manitoba (HS27010). The study used linked, de-identified administrative healthcare and laboratory data held within the Manitoba Centre for Health Policy Population Health Research Data Repository.

### Consent to Participate

The requirement for individual informed consent was waived by the Human Research Ethics Board at the University of Manitoba.

### Consent for Publication

Not applicable. All findings are presented in aggregate form.

### Data accessibility statement

Data are not available.

